# Effects of the SAFE Loop on Incident Reporting in Hospital Nursing Units: A Cluster Randomized Clinical Trial

**DOI:** 10.64898/2026.12.27.26371568

**Authors:** Teryl K. Nuckols, Carl T. Berdahl, Tara N. Cohen, Nabeel Qureshi, Sungjin Kim, Donna Leang, Pamela Roberts, Bernice L. Coleman, Falisha F. Kanji, Andrew J. Henreid, Brandon T. Truong, Johan Carrascoza-Bolanos, Edward G. Seferian, the SAFE Loop Authorship Group

## Abstract

**Background:** Hospitals widely employ incident reporting systems to improve patient safety. However, underreporting is common, higher-priority problems are under detected, and reports contain limited information about the work-system factors that contribute to errors.

**Objective:** To test the effect of the Safety Action Feedback and Engagement (SAFE) Loop on incident reporting practices.

**Setting:** Large academic hospital in Los Angeles, California.

**Participants:** 20 acute care nursing units.

**Design:** Randomization allocated nursing units to the SAFE Loop or usual care arm in a 1:1 ratio.

**Intervention:** The SAFE Loop elicited input from nurses regarding local medication safety concerns, invited unit leaders and front-line nurses to select one (“Target Event”), taught nurses to report Target Events and describe preconditions for error, reminded nurses to report, conducted investigations and developed mitigation plans, and distributed this information to nurses. Usual care involved passive reporting with follow-up by unit leaders and a hospital-wide medication safety committee.

**Outcome Measures:** Measures included rates of medication-related incident reports per 1000 patient-days, Target Events per 1000 patient-days, and numbers of work-system factors per report. Using the differences-in-differences design, we examined temporal changes from six-month baseline periods to six-month trial periods and then compared temporal changes between arms.

**Results:** There were 996 eligible medication-related reports and 79 Target Event reports. Medication-related reporting rates increased within the SAFE Loop arm from 3.19 to 3.96 per 1000 patient-days (rate ratio [RR] 1.24; 95% confidence interval [CI] 1.02-1.51; p=0.025), and the temporal change was larger in the SAFE Loop vs. usual care arm (RR 1.35; 95% CI 1.04 -1.75, p=0.024). Target Event reporting rates more than doubled in the SAFE Loop arm (RR: 2.15; 95% CI 0.99-4.68; p-value=0.056), but the difference-in-differences estimate was not significant (RR 2.25, 95% CI 0.88-5.71, p=0.089). The number of work-system factors per report was stable over time in the SAFE Loop units, including relative to usual care units (difference-in-differences 0.02 factors per report; 95% CI -0.14-0.18; p=0.932).

**Conclusions:** The SAFE Loop is a novel clinician-centered, proactive intervention that can improve hospital incident reporting systems by focusing on local safety concerns and increasing reporting rates.

**Key Messages:**

- **What is already known on this topic:** Hospital incident reporting systems are limited by underreporting in general, under-detection of higher-priority safety problems, and reports that contain limited information about the work-system factors that contribute to errors.
- **What this study adds:** This trial randomized 20 acute care nursing units at one hospital to the proactive, multifaceted, and clinician-centered Safety Action Feedback and Engagement (SAFE) Loop or usual care in a 1:1 ratio. Medication-related reporting rates increased significantly within the SAFE Loop arm, and the temporal change was significantly larger in the SAFE Loop vs. usual care arm.
- **How this study might affect research, practice or policy:** Hospitals can use the novel SAFE Loop intervention to improve incident reporting systems by focusing on local safety concerns and increasing reporting rates.

## INTRODUCTION

In hospitals, 10-25% of inpatients experience adverse events, of which 25-44% are preventable.^1–4^ Effective strategies for enhancing safety emphasize robust system-level solutions and positive, proactive organizational cultures.^5–7^ Regulatory bodies view incident reporting systems that identify near misses, learn from them, and produce system-level changes to be fundamental pillars of hospital patient safety programs.^8,9^

Nonetheless, hospital reporting systems have well-documented shortcomings, despite widespread use for over 50 years.^10^ Few incidents are reported relative to the number that occur.^9,11–16^ At large hospitals, nurses typically submit tens of thousands of reports per year, but high-priority incidents are under-detected.^16,17^ Other high-risk industries use incident reporting narratives to gain critical, nuanced insights into work-system factors that elevate the risk of human error, but such insights are rare in hospital incident reports.^18–21^ Barriers to effective reporting include uncertainty about what types of events to report and what information to include, and fear of blame.^13,16,22–24^ Moreover, mechanisms are under-developed for conducting follow-up investigations and communicating findings back to clinicians and staff, which further deters reporting.^9,13,14,16^ Few rigorous studies have experimented with novel strategies for improving hospital reporting systems.^9,11,25,26^

To address these challenges, our team conducted a randomized controlled trial of the Safety Action Feedback and Engagement (SAFE) Loop, a multifaceted intervention designed to transform hospital incident reporting systems into more effective tools for supporting organizational learning and patient safety. The SAFE Loop is grounded in principles of human factors engineering, continuous quality improvement, the diffusion of innovations, and implementation science.^27–33^ By prioritizing safety issues by potential rather than actual harm, the SAFE Loop functions proactively. The intervention centers on frontline clinicians and their leaders, by asking them to prioritize the safety issues for investigation, learn what and how to report the chosen safety issues, contribute insights to investigations, select mitigation strategies, and receive summaries of findings and mitigation plans. Although the SAFE Loop could apply to any patient safety problem and be used by all types of clinicians, the trial focused on medication-related issues, due to their importance in hospitals,^1,16^ and clinical nurses, due to their roles in medication safety and engagement in incident reporting.^16,17,34,35^ The present analysis examines primary outcomes reflecting reporting practices on nursing units, specifically incident reporting rates and the inclusion of contributing work-system factors in incident report narratives.

## METHODS

This work adheres to the CONSORT 2025 Statement, CONSORT recommendations for pragmatic and cluster randomized trials,^36–38^ and SQUIRE 2.0 guidelines.^39^ The trial is registered (NCT05381441).^40^ Prior publications address the trial protocol,^41^ intervention development and pilot testing,^42^ and the training in reporting.^43^ A concurrent paper describes information learned from SAFE Loop implementation.^44^

### Setting and Participants

The study site was a large quaternary academic hospital in Los Angeles, California. Twenty acute care nursing units were eligible, including their associated nurses and patients. We excluded one acute care unit that participated in pilot testing,^42^ as well as clinics, procedure and post-anesthesia areas, and diagnostic and therapeutic services.

### Trial Design and Completion

This parallel-group, open-label, superiority trial randomized nursing units to the SAFE Loop or usual care in a 1:1 ratio (i.e., 10 units per arm). To optimize oversight of implementation, nursing units were also randomly assigned to two waves in a 1:1 ratio (i.e., 10 units per wave). To balance nursing unit types across these four trial conditions (2 arms x 2 waves), we used blocked randomization. There were five types of blocks with four nursing units each: (1) adult intensive care units; (2) surgical units; (3) larger medical units; (4) smaller medical units and the emergency department; and (5) obstetric/postpartum and pediatric units. A research associate used Research Electronic Data Capture (REDCap, Nashville, TN)^45,46^ to randomly assign pairs of intervention and control units within each block.

Each implementation wave lasted six months. Wave 1 started on June 3, 2022. Wave 2 was divided into two wavelets and ended on June 16, 2025. Blinding to allocation was maintained for control nursing units and for research staff involved in data collection. Allocation was concealed from each intervention unit until implementation started; blinding was infeasible.

### Context / Baseline / Usual Care

The hospital had proactive, multifaceted, organization-wide systems to support patient safety. An interdisciplinary committee of physicians, pharmacists, nurses, and other experts oversaw medication safety. Nurses used electronic medication dispensing systems, intravenous infusion pumps with clinical decision support, and barcoding systems. To support electronic incident reporting, the hospital used the RLDatix platform (Datix Limited, London, United Kingdom), which has structured fields and unlimited space for a free-text narrative description. After reports were submitted, the reports were routed to local nursing unit leaders and the interdisciplinary committee review for follow up investigation and action as needed.^44^

### SAFE Loop Intervention

Six steps were undertaken separately on each unit.^42,44^ (1) *Input:* To enhance engagement, trained champions solicited input from nursing unit leaders and front-line nurses about local medication safety concerns. Champions were typically physicians or nurses with experience working on the unit. (2) *Selection of Target Event:* Because uncertainty about what to report inhibits reporting, champions worked with unit leaders to prioritize one safety concern (a “Target Event”). (3) *Training:* A mandatory online learning module instructed nurses to report instances of their unit’s Target Event; prioritize near misses; and describe contributing work-system factors, specifically system-based preconditions for error.^47,48^ (4) *Stimulated reporting:* Champions posted and emailed flyers, visited nursing huddles at shift changes, and distributed badge buddies that reinforced the training. (5) *Investigation:* Champions conducted abbreviated root cause analyses of each Target Event^49,50^ by collaborating with unit directors and hospital safety leaders, reviewing incident reports, interviewing nurses and other stakeholders, performing targeted literature searches, and then developing a synopsis of the investigation. (6) *Feedback:* Champions met with unit leaders and other operational leaders to select mitigation strategies, and added the planned strategies to the synopsis. Nursing unit leaders distributed the synopsis to front-line nurses and implemented the mitigation strategies.

### Measures and Data Collection

Each intervention unit and its paired control had a six-month period for collecting trial outcome data, and a preceding six-month period for baseline data. For units in wave 1, baseline periods occurred from February 13 to August 14, 2022, and trial periods from August 15, 2022 to February 15, 2023. For wave 2, baseline periods were from November 19, 2023 to December 15, 2024, and trial periods from May 20, 2024 to June 16, 2025.

#### Descriptive Measures

##### Randomization

Hospital operational datasets provided nursing unit characteristics as well as numbers of nurses and patient-days of care.^51^

##### Fidelity to SAFE Loop

The research team tracked variables for each SAFE Loop step including: (1) Input: numbers of medication safety issues submitted for consideration; (2) Selection of Target Event: numbers of medication safety issues chosen; (3) Training: number and proportion of nurses who completed the assigned online module; (4) Stimulated reporting: numbers of events for which flyers were distributed, nursing huddles attended, and badge buddies distributed; (5) Investigation: number of contributing work-system factors detected; (6) Feedback: numbers of mitigation strategies chosen and mitigation plans distributed.

##### Incident reports

Hospital incident reporting datasets provided medication-related reports from study periods, including all types of medications, stages in medication therapy, routes of administration, and patient safety issues. Reports were ineligible if the incidents did not involve patients (e.g., only visitors or staff) or medication safety (e.g., only addressing regulatory documentation requirements related to disposal of any unused controlled substances). Variables included stage(s) of medication therapy, type(s) of medication errors; route(s) of administration ordered, and severity of patient harm (National Coordinating Council for Medication Error Reporting and Prevention [NCC MERP] categories A to I).^51^ These were selected by the reporter, except that the interdisciplinary committee updated harm assessments after any follow-up work.

We used a highly reliable review process to confirm incident report eligibility, identify instances of Target Events chosen by the SAFE Loop units (**Appendix**), and identify and classify contributing factors within incident report narratives.^19,52^ Work-system factors were categorized according to the Human Factors Analysis and Classification System for Healthcare (HFACS-Healthcare).^31,53^ Patient factors were categorized as per prior work.^18^

A PhD-trained expert in human factors engineering trained three research associates, assessed proficiency, and monitored the review process. For each individual contributing factor described within an incident report narrative, the analysts excerpted relevant text, assigned and recorded a work-system or patient factor category, and then met to discuss and reach consensus. The research team, which included experienced hospital-based physicians, nurses, and pharmacists, adjudicated any areas of uncertainty. For 200 randomly sampled reports, inter-rater agreement was substantial (pooled Kappa=0.83).

##### Trial Outcomes

We calculated study measures for each trial arm and study period. Outcomes were prespecified except where noted.

#### Reporting rates

Measures reflected rates of reports per 1,000 patient-days at the nursing unit level, including reports addressing (1) all eligible medication-related incidents (primary), and (2) instances of Target Events (secondary). Hospital datasets provided numbers of patient-days of care per nursing unit during each study period. Because Target Events were selected during the trial, this reporting rate was a secondary outcome measure.

#### Contributing factors

The outcome measure was the number of contributing work-system factors per medication-related report (primary). A secondary post-hoc analysis examined preconditions for human errors and violations (HFACS-Healthcare Tier 3), because these were the main focus of the training in incident reporting. A prespecified negative control measure was the number of patient factors per report.

### Analysis

#### Descriptive Analysis

##### Randomization

We created a CONSORT diagram and described nursing unit characteristics for each trial arm.

##### Fidelity to SAFE Loop

We tracked completion of SAFE Loop steps.

##### Incident reports

Unadjusted incident reporting rates, incident characteristics, and contributing factors in each arm and study period were described.

#### Multivariable Analysis

Hypotheses were that, from the baseline to trial period, reporting rates and numbers of work-system factors per report would increase, and numbers of patient factors per report would not change, in the SAFE Loop vs. usual care arm.

##### Reporting rates

We analyzed the number of reports per 1,000 patient-days using mixed-effects Poisson regression models with patient-days included as an offset. Each model included fixed effects for study arm (SAFE Loop, usual care), period (baseline, trial), their interaction, and implementation wave (one, two), and random intercepts for nursing unit and block to account for repeated measures and randomization scheme. The goodness of fit for each model was examined using residuals.^54^ The intervention effect was estimated using the study arm-by-period interaction and reported as a rate ratio along with 95% confidence intervals (CI). To control for type I error, we adjusted p-values using the Holm method^55^ and confidence intervals (CI) using the Bonferroni method.^56^ We tested a three-way interaction among study arm, period, and wave using likelihood ratio test; since this was not statistically significant, wave was included as a covariate. Separate analyses examined medication-related reports and reports on Target Events.

Power calculations: Historical data suggested that each nursing unit would provide an average of 7,362 patient-days of care and 16.6 reports per 6-month period, yielding 2.26 reports per 1000 patient-days. We calculated minimum detectable differences in outcomes as functions of the between-cluster coefficient of variation (CV), using two-sided t-tests for Poisson rates with 80% power at 5% significance level. No interim analyses were performed.

##### Contributing factors

Analytical methods were the same as above, except as noted. We analyzed numbers of work-system factors and patient factors per report using mixed-effects generalized additive models for location, scale and shape (GAMLSS)^57^ with one-inflated Poisson and Poisson-inverse Gaussian distributions, respectively. For the number of work-system factors, we derived overall marginal means by integrating Poisson count (µ, mu) and the one-inflation (σ, sigma) components of the models, and estimated 95% CI and p-values using non-parametric bootstrapping with 1,000 replicates. Secondary analyses examined: (1) reports on Target Events (preplanned), and (2) work-system factors that reflected preconditions for human errors (post-hoc).

Power calculations: Methods were the same as for reporting rates. Prior studies counted an average of 0.7 work-system factors per incident report.^18,52^ For CV of 0.01-0.20, the minimum detectable difference was 0.299-0.391 factors per report (without an implementation trend).

All analyses were performed using R software (v 4.4.3) with two-sided tests at a significance level of 0.05.^58^

#### Human Subjects

The institutional review board (IRB) approved this study (STUDY00001025), determining that the intervention was a quality improvement activity whereas data analysis constituted research. Informed consent was waived. An independent external Data and Safety Monitor approved all study procedures.

## RESULTS

### Descriptive Analysis

#### Randomization

**Figure 1** shows the allocation of nursing units to trial arms. Intervention and usual care units were generally similar, although bed-days of care were somewhat higher in the intervention arm (**Table 1**). Cross-overs did not occur at the unit level; however, individual float pool nurses could work on an intervention unit and other units concurrently.

**Figure 1:**
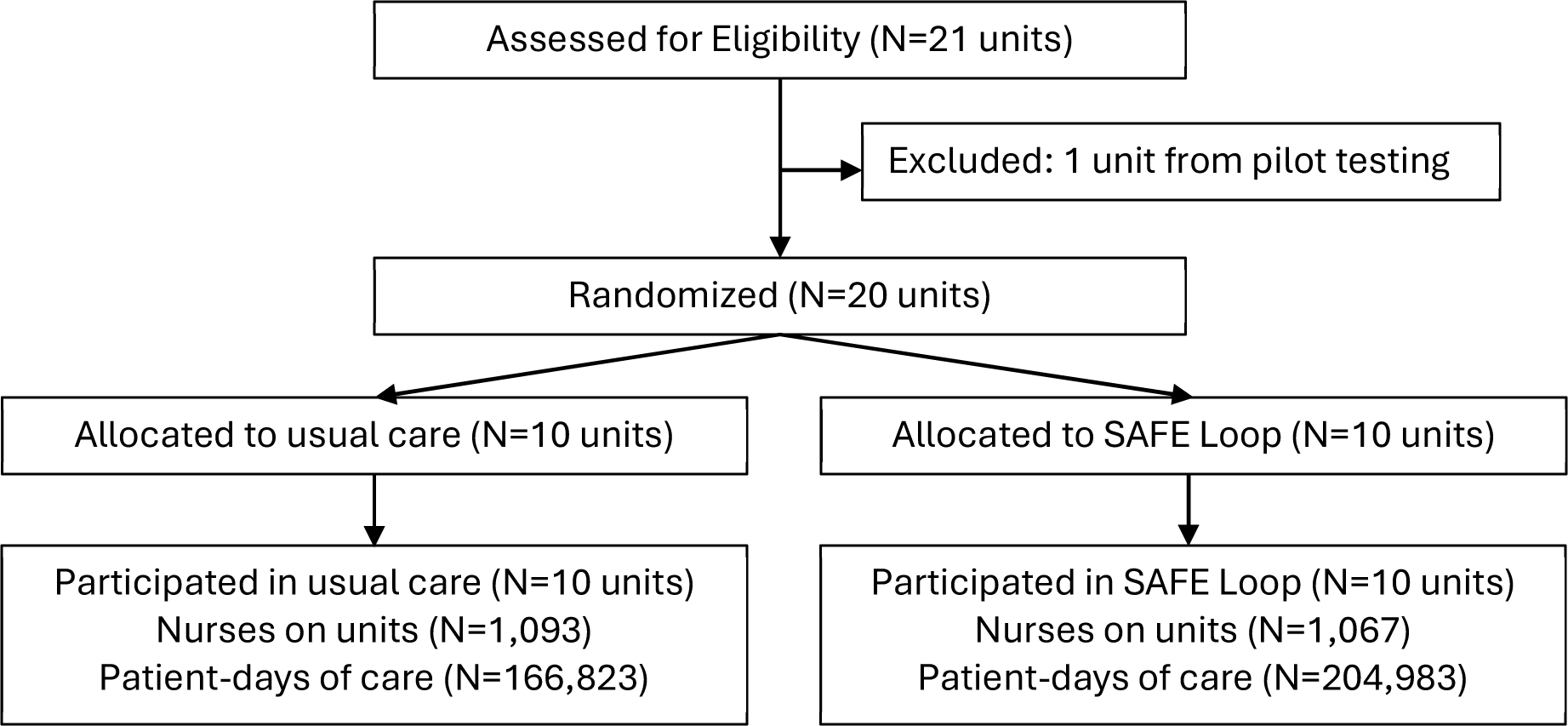
Randomization of Acute Care Nursing Units to Usual Care vs. SAFE Loop (CONSORT Diagram)

**Table 1:**
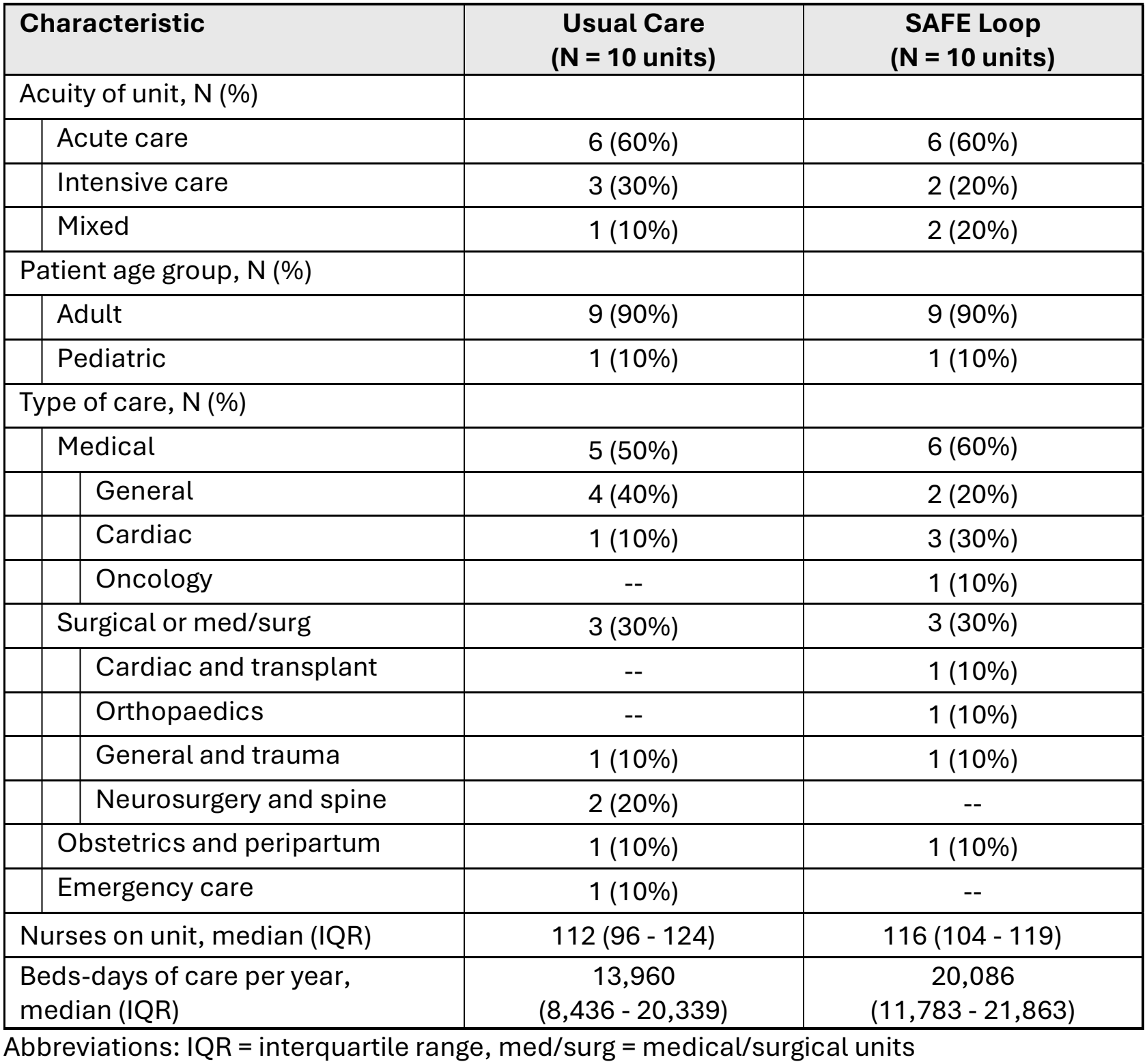
Characteristics of Nursing Units in SAFE Loop Intervention Arm vs. Usual Care Arm.

| **Characteristic** |  |  | **Usual Care<br>(N = 10 units)** | **SAFE Loop<br>(N = 10 units)** |
|---|---|---|---|---|
| Acuity of unit, N (%) |  |  |  |  |
|  | Acute care |  | 6 (60%) | 6 (60%) |
|  | Intensive care |  | 3 (30%) | 2 (20%) |
|  | Mixed |  | 1 (10%) | 2 (20%) |
| Patient age group, N (%) |  |  |  |  |
|  | Adult |  | 9 (90%) | 9 (90%) |
|  | Pediatric |  | 1 (10%) | 1 (10%) |
| Type of care, N (%) |  |  |  |  |
|  | Medical |  | 5 (50%) | 6 (60%) |
|  |  | General | 4 (40%) | 2 (20%) |
|  |  | Cardiac | 1 (10%) | 3 (30%) |
|  |  | Oncology | -- | 1 (10%) |
|  | Surgical or med/surg |  | 3 (30%) | 3 (30%) |
|  |  | Cardiac and transplant | -- | 1 (10%) |
|  |  | Orthopaedics | -- | 1 (10%) |
|  |  | General and trauma | 1 (10%) | 1 (10%) |
|  |  | Neurosurgery and spine | 2 (20%) | -- |
|  | Obstetrics and peripartum |  | 1 (10%) | 1 (10%) |
|  | Emergency care |  | 1 (10%) | -- |
| Nurses on unit, median (IQR) |  |  | 112 (96 - 124) | 116 (104 - 119) |
| Beds-days of care per year, median (IQR) |  |  | 13,960<br>(8,436 - 20,339) | 20,086<br>(11,783 - 21,863) |

Abbreviations: IQR = interquartile range, med/surg = medical/surgical units

#### Fidelity to SAFE Loop

Across the 10 intervention units, all six steps in the SAFE Loop were completed. (1) Input: nurses submitted 32 medication safety issues for consideration. (2) Selection of Target Event: Unit leaders selected 10 medication safety issues (listed in **Appendix**). (3) Training: Of 1,137 nurses assigned to mandatory training, 1,034 nurses completed it (90.9%). (4) Stimulated reporting: Champions distributed flyers for 10 events, visited over 40 nursing huddles, and distributed about 850 badge buddies. (5) Investigation: Abbreviated RCAs identified 175 contributing work-system factors. (6) Feedback: Nursing unit leaders selected 24 mitigation strategies and distributed 10 mitigation plans.

#### Incident reports

We obtained 2,050 incident reports, of which 1,054 were ineligible (reflected regulatory documentation), leaving 996 eligible medication-related reports (**Table 2**). Incidents most often involved medication administration, incorrect dosing, and the oral/enteral route, and reflected near-miss errors.

**Table 2:** Characteristics of Eligible Medication-related Incident Reports from Usual Care and SAFE Loop Nursing Units during the Baseline and Trial Periods (Unadjusted)

| **Study arm** | **Usual Care** |  | **SAFE Loop** |  |
| **Time period** | **Baseline** | **Trial** | **Baseline** | **Trial** |
|---|---|---|---|---|
| Nursing units, N | 10 | 10 | 10 | 10 |
| Incident reports, N | 187 | 169 | 280 | 360 |
| Rate per 1,000 patient-days |  |  |  |  |
| Mean (± SD) | 4.2 (± 5.0) | 3.2 (± 2.5) | 4.0 (± 3.2) | 5.3 (± 5.9) |
| Median (IQR) | 2.8 (0.9 - 4.1) | 3.0 (1.7 - 3.6) | 3.2 (2.2 – 4.0) | 3.6 (2.8 - 5.0) |
| **Characteristics from Structured Fields in the Incident Report** |  |  |  |  |
| Stages in therapy, N (%)* |  |  |  |  |
| Prescribing/ordering | 12 (13%) | 4 (7.8%) | 26 (21%) | 19 (16%) |
| Dispensing | 23 (25%) | 9 (18%) | 22 (18%) | 40 (33%) |
| Administering | 64 (70%) | 46 (90%) | 99 (79%) | 76 (63%) |
| Monitoring | 14 (15%) | 4 (7.8%) | 19 (15%) | 10 (8.3%) |
| Missing | 96 | 118 | 155 | 239 |
| Error types, N (%)* |  |  |  |  |
| Incorrect dose | 56 (30%) | 55 (33%) | 103 (37%) | 126 (35%) |
| Incorrect medication | 7 (3.7%) | 7 (4.1%) | 10 (3.6%) | 16 (4.5%) |
| Incorrect order | 9 (4.8%) | 5 (3.0%) | 13 (4.6%) | 24 (6.7%) |
| Incorrect patient | 13 (7.0%) | 15 (8.9%) | 17 (6.1%) | 21 (5.9%) |
| Incorrect route/site | 1 (0.5%) | 1 (0.6%) | 5 (1.8%) | 2 (0.6%) |
| Incorrect technique | 10 (5.4%) | 6 (3.6%) | 11 (3.9%) | 12 (3.3%) |
| Incorrect timing | 4 (2.1%) | 7 (4.1%) | 11 (3.9%) | 19 (5.3%) |
| Known allergy | 1 (0.53%) | 0 (0%) | 0 (0%) | 0 (0%) |
| Monitoring error | 7 (3.7%) | 0 (0%) | 4 (1.4%) | 5 (1.4%) |
| Medication supply | 29 (16%) | 20 (12%) | 36 (13%) | 44 (12%) |
| Documentation | 12 (6.4%) | 9 (5.3%) | 14 (5%) | 16 (4.5%) |
| Missing | 0 | 0 | 0 | 1 |
| Routes of administration ordered, N (%)* |  |  |  |  |
| Enteral | 70 (37%) | 71 (42%) | 166 (59%) | 181 (50%) |
| Intravenous | 101 (54%) | 86 (51%) | 123 (44%) | 156 (43%) |
| Intramuscular/subcutaneous | 11 (5.9%) | 8 (4.7%) | 7 (2.5%) | 12 (3.3%) |
| Respiratory tract | 3 (1.6%) | 2 (1.2%) | 1 (0.4%) | 5 (1.4%) |
| Topical/mucosal | 5 (2.7%) | 1 (0.6%) | 2 (0.7%) | 4 (1.1%) |
| Central nervous system injection | 9 (4.8%) | 5 (3.0%) | 8 (2.9%) | 1 (0.3%) |
| Other | 1 (0.5%) | 0 (0%) | 0 (0%) | 0 (0%) |
| Missing | 0 | 0 | 0 | 1 |
| Severity of patient harm (NCC MERP Category), N (%) |  |  |  |  |
| Capacity for error or error did not reach patient (A-B) | 31 (30%) | 20 (23%) | 44 (29%) | 78 (36%) |
| Error that reached patient without harm (C-D) | 61 (59%) | 54 (62%) | 102 (68%) | 124 (57%) |
| Error with temporary harm or prolonged hospitalization (E-F) | 10 (9.7%) | 12 (14%) | 5 (3.3%) | 13 (6.0%) |
| Error with permanent harm, threat to life, or death (G-I) | 1 (1.0%) | 1 (1.2%) | 0 (0%) | 2 (0.9%) |
| Missing | 84 | 82 | 129 | 142 |
| **Contributing Factors Described in the Narrative Section of Incident Reports** |  |  |  |  |
| **Work-System Factors** |  |  |  |  |
| Total factors, N | 201 | 176 | 328 | 417 |
| Number per incident report |  |  |  |  |
| Mean (± SD) | 1.07 (± 0.58) | 1.04 (± 0.61) | 1.17 (± 0.69) | 1.16 (± 0.72) |
| Median (IQR) | 1 (1 - 1) | 1 (1 - 1) | 1 (1 - 1) | 1 (1 - 1) |
| Types, HFACS-Healthcare categories, N (%)* |  |  |  |  |
| Organizational (Tier 1) | 5 (2.5%) | 5 (2.8%) | 11 (3.4%) | 24 (5.8%) |
| Supervisory (Tier 2) | 0 (0%) | 0 (0%) | 1 (0.3%) | 2 (0.5%) |
| Preconditions (Tier 3) † | 45 (22%) | 34 (19%) | 71 (22%) | 110 (26%) |
| Physical environment | 0 (0%) | 0 (0%) | 1 (0.3%) | 1 (0.2%) |
| Tools/technology | 22 (11%) | 13 (7.4%) | 21 (6.4%) | 55 (13%) |
| Task | 1 (0.5%) | 5 (2.8%) | 7 (2.1%) | 13 (3.1%) |
| Mental state | 3 (1.5%) | 1 (0.6%) | 7 (2.1%) | 3 (0.7%) |
| Physiological state | 0 (0%) | 0 (0%) | 0 (0%) | 0 (0%) |
| Fitness for duty | 0 (0%) | 0 (0%) | 0 (0%) | 0 (0%) |
| Communication | 15 (7.5%) | 11 (6.3%) | 24 (7.3%) | 22 (5.3%) |
| Coordination | 4 (2.0%) | 4 (2.3%) | 11 (3.4%) | 15 (3.6%) |
| Leadership | 0 (0%) | 0 (0%) | 0 (0%) | 1 (0.2%) |
| Unsafe acts (Tier 4) | 151 (75%) | 137 (78%) | 245 (75%) | 281 (67%) |
| **Patient Factors** |  |  |  |  |
| Total factors, N | 31 | 35 | 50 | 57 |
| Number per incident report |  |  |  |  |
| Mean (± SD) | 0.17 (± 0.47) | 0.21 (± 0.56) | 0.18 (± 0.49) | 0.16 (± 0.45) |
| Median (IQR) | 0 (0 - 0) | 0 (0 - 0) | 0 (0 - 0) | 0 (0 - 0) |
| Types, N (%)* |  |  |  |  |
| Illness | 14 (45%) | 14 (40%) | 14 (28%) | 32 (56%) |
| Anatomy | 0 (0%) | 0 (0%) | 0 (0%) | 0 (0%) |
| Neuro/psychiatric | 1 (3%) | 0 (0%) | 4 (8%) | 2 (3.5%) |
| Behavior | 1 (3%) | 14 (40%) | 7 (14%) | 8 (14%) |
| Preferences | 4 (13%) | 4 (11%) | 11 (22%) | 9 (16%) |
| Name | 1 (3%) | 0 (0%) | 1 (2%) | 2 (4%) |
| Visitor | 4 (13%) | 3 (9%) | 13 (26%) | 4 (7%) |
| **Incident Reports on Target Events‡** |  |  |  |  |
| Incident reports, N (%) | 16 (8.6%) | 15 (8.9%) | 15 (5.4%) | 33 (9.2%) |
| Rate per 1,000 patient-days |  |  |  |  |
| Mean (± SD) | 0.37 (± 0.6) | 0.32 (± 0.47) | 0.21 (± 0.31) | 0.46 (± 0.4) |
| Median (IQR) | 0.17 (0.09 - 0.37) | 0.23 (0.0 - 0.29) | 0.04 (0.0 - 0.37) | 0.42 (0.14 - 0.81) |
| Work-system factors per report, median (IQR) | 1 (1 - 1) | 1 (1 - 2) | 1 (1 - 1) | 1 (1 - 1) |
| Patient factors per report, median (IQR) | 0 (0 - 0) | 0 (0 - 1) | 0 (0 - 0) | 0 (0 - 0) |

Abbreviations: SD, standard deviation; IQR, interquartile range; IM, intramuscular; SC, subcutaneous; IV, intravenous; CNS, central nervous system; NCC MERP, National Coordinating Council for Medication Error Reporting; HFACS-Healthcare, Human Factors Analysis and Classification System for Healthcare.
\*All that apply.
† The SAFE Loop trained nurses to describe the system-level preconditions of human errors in the free-text narrative section of incident reports. Tier 3 of the HFACS-Healthcare taxonomy addresses system-level preconditions.
‡ For each nursing unit in the SAFE Loop arm, unit leaders selected a specific Target Event as the focus of improvement efforts. For intervention units, data reflect incident reports addressing the unit’s own Target Event. For usual care units, data reflect incident reports addressing any of the Target Events for nursing units in the same implementation wave.

For Target Events, we identified 79 reports. On SAFE Loop units, nurses submitted 15 instances of their own unit’s Target Event at baseline and 33 during the trial period (an increase of 120%), reflecting 5.4% and 9.2% of all medication-related incidents, respectively. On control units, nurses submitted 16 (baseline) and 15 (trial period) instances of Target Events selected by SAFE Loop nursing units in the contemporaneous implementation wave, corresponding to 8.6-8.9% of all medication-related incidents.

Narratives typically described one contributing work-system factor per report. Unsafe acts (human errors or violations) comprised 67-78% of factors. Preconditions for error increased from 22% to 26% of factors on SAFE Loop units, and declined from 22% to 19% on usual care units. Patient factors were described infrequently.

### Multivariable Analysis

#### Reporting rates

Model-estimated medication-related reporting rates increased significantly in the SAFE Loop arm from the baseline to trial period (**Table 3**, **Appendix**) and did not significantly change in the usual care arm. Moreover, the temporal change was significantly larger in the SAFE Loop vs. usual care arm. There was no statistically significant evidence of variation by implementation wave in intervention effect (three-way interaction p=0.373) or reporting rate (p=0.096).

**Table 3:** Effect of SAFE Loop Intervention on Rates of Eligible Incident Reports per 1,000 Patient-days on Each Nursing Unit, Adjusted Analyses.

| **Measures** |  | **Baseline<br>Rate** | **Trial<br>Rate** | **Rate Ratio\*** | **p-value** |
|---|---|---|---|---|---|
| **Rate of medication-related incident reports** |  |  |  |  |  |
|  | Nursing units in usual care arm, mean (95% CI) | 2.18<br>(0.99, 4.82) | 2.01<br>(0.91, 4.45) | 0.92<br>(0.71, 1.20)<sup>†</sup> | 0.787<sup>†</sup> |
|  | Nursing units in SAFE Loop arm, mean (95% CI) | 3.19<br>(1.46, 6.98) | 3.96<br>(1.82, 8.64) | 1.24<br>(1.02, 1.51)<sup>†</sup> | 0.025<sup>†‡</sup> |
| Difference in temporal change between arms, mean (95% CI) |  | - | - | 1.35<br>(1.04, 1.75) | 0.024<sup>‡</sup> |
| **Rate of incident reports on Target Events**<sup>§</sup> |  |  |  |  |  |
|  | Nursing units in usual care arm, mean (95% CI) | 0.16<br>(0.06, 0.40) | 0.15<br>(0.06, 0.39) | 0.96<br>(0.39, 2.35)<sup>†</sup> | >0.99<sup>†</sup> |
|  | Nursing units in SAFE Loop arm, mean (95% CI) | 0.12<br>(0.05, 0.31) | 0.26<br>(0.11, 0.62) | 2.15<br>(0.99, 4.68)<sup>†</sup> | 0.056<sup>†</sup> |
| Difference in temporal change between arms, mean (95% CI) |  | - | - | 2.25<br>(0.88, 5.71) | 0.089 |

Abbreviations: 95% CI, 95% confidence interval.
\* Each estimated rate ratio (95% CI) is expressed as the ratio of the estimated marginal mean outcomes, averaged over all other variables included in the model.
<sup>†</sup> To account for multiple comparisons, confidence intervals were adjusted using the Bonferroni method and p-values were adjusted using the Holm method.
<sup>‡</sup> p<0.05;
<sup>§</sup> For each nursing unit in the SAFE Loop arm, unit leaders selected a specific Target Event as the focus of improvement efforts. For intervention units, data reflect incident reports addressing the unit’s own Target Event. For usual care units, data reflect incident reports addressing any of the Target Events for nursing units in the same implementation wave.

For Target Events, the reporting rate more than doubled from the baseline to trial period in the SAFE Loop units, although this change was not statistically significant (p = 0.056). The rate did not rise on usual care units, and the temporal change was larger in the SAFE Loop vs. usual care arm, although not statistically significant (p = 0.089). There was no three-way interaction effect between study arm, period, and wave (p=0.309), or relationship between reporting rates and wave (p=0.519).

#### Contributing factors

In both arms, the model-estimated marginal mean number of work-system factors per report remained stable from baseline to the trial period, and temporal changes were similar between arms (**Table 4**). There was no evidence that the study arm-by-time period effect varied by wave (three-way interaction p=0.112). The number of factors per report was higher in wave two than wave one units (difference=0.09; 95% CI 0.03-0.19; p=0.012). For preconditions for errors, the mean number per report did not change significantly in either arm, and the difference in temporal changes between the SAFE Loop vs. usual care arms (+0.10 more factors per report, relative to a baseline of 0.25) was not statistically significant.

**Table 4:** Effect of SAFE Loop Intervention on Numbers of Contributing Work-System and Patient Factors per Eligible Medication-related Incident Report, Adjusted Analyses.

|  |  | **Baseline** | **Trial** | **Difference \*** | **p-value** |
|---|---|---|---|---|---|
| **Work-system factors per incident report<sup>†</sup>** |  |  |  |  |  |
| *All HFACS-Healthcare tiers and categories (prespecified analysis)* |  |  |  |  |  |
|  | Nursing units in usual care arm, mean factors per report (95% CI) | 1.05<br>(0.98, 1.13) | 1.02<br>(0.93, 1.10) | -0.04<br>(-0.17, 0.10)<sup>‡</sup> | >0.99<sup>‡</sup> |
|  | Nursing units in SAFE Loop arm, mean factors per report (95% CI) | 1.17<br>(1.08-1.24) | 1.15<br>(1.07, 1.22) | -0.02<br>(-0.14, 0.12)<sup>‡</sup> | >0.99<sup>‡</sup> |
| Difference in temporal change between arms (95% CI) |  | - | - | 0.02<br>(-0.14, 0.18) | 0.932 |
| *HFACS-Healthcare Tier 3: System-level preconditions for error (post-hoc analysis)* |  |  |  |  |  |
|  | Nursing units in usual care arm, mean factors per report (95% CI) | 0.24<br>(0.17, 0.39) | 0.21<br>(0.14, 0.35) | -0.03<br>(-0.27, 0.18)<sup>‡</sup> | >0.99<sup>‡</sup> |
|  | Nursing units in SAFE Loop arm, mean factors per report (95% CI) | 0.25<br>(0.18, 0.33) | 0.31<br>(0.24, 0.40) | 0.06<br>(-0.08, 0.21)<sup>‡</sup> | 0.614<sup>‡</sup> |
| Difference in temporal change between arms (95% CI) |  | - | - | 0.10<br>(-0.07, 0.32) | 0.243 |
| **Patient factors per incident report** |  |  |  |  |  |
|  | Nursing units in usual care arm, mean factors per report (95% CI) | 0.17<br>(0.10, 0.24) | 0.22<br>(0.13, 0.30) | 0.04<br>(-0.06, 0.14) | >0.99 |
|  | Nursing units in SAFE Loop arm, mean Factors per Report (95% CI) | 0.17<br>(0.12, 0.23) | 0.15<br>(0.11, 0.20) | -0.02<br>(-0.10, 0.05) | >0.99 |
| Difference in temporal change between arms (95% CI) |  | - | - | -0.07<br>(-0.20, 0.06) | 0.317 |

Abbreviations: HFACS-Healthcare, Human Factors Analysis and Classification System for Healthcare; 95% CI, 95% confidence interval.
\* Difference in the marginal estimates across all reports and nursing units.
**<sup>†</sup>** Each marginal estimate (95% CI) was derived by combining the non-one Poisson mean (µ) and the one-inflation probability (σ), E(Y) = µ\*(1-σ) + σ, averaged over all other variables included in the model from a bootstrap with 1,000 resamples, and two-sided p-value was computed from the empirical distribution of simulation-based marginal contrasts under the null hypothesis of no difference.
<sup>‡</sup> To account for multiple comparisons, confidence intervals were adjusted using the Bonferroni method and p-values were adjusted using the Holm method.

There was no evidence that SAFE Loop affected the number of patient factors per report, relative to usual care.

Results on total factors were similar for reports on Target Events (**Appendix**).

## DISCUSSION

This trial randomized 20 hospital nursing units to usual care or the Safety Action Feedback and Engagement (SAFE) Loop. This multifaceted intervention was designed to improve incident reporting practices by prioritizing local medication safety problems (Target Events) and by training nurses in what and how to report, including how to recognize preconditions for error in the work environment. The SAFE Loop produced a statistically significant relative increase in overall medication-related reporting rates compared with usual care (rate ratio 1.35), driven by a significant increase in reporting rates on intervention units. The rate of reports specifically addressing Target Events more than doubled on the SAFE Loop units, but limited sample sizes led to imprecise estimates. However, counter to study hypotheses, improvements were not detected in the richness of information in incident report narratives, including details about preconditions for error.

To our knowledge, this is the first randomized trial of an intervention to improve incident reporting in hospitals. Historical initiatives sought to increase reporting rates or create electronic reporting interfaces, whereas recent studies have employed multiple strategies to improve safety culture, lower reporting burden, and enhance monitoring and feedback. Swanson et al. evaluated a crew resource management intervention that combined ongoing teamwork and just-culture training, expectations for error reporting, a service-line-specific incident learning system, weekly process control monitoring, and multidisciplinary incident review. The intervention was associated with a five-fold increase in reporting rates.^59^ Kurapati et al. used statistical process control methods to monitor and provide feedback on anonymous incident reporting at the VA;^60^ rates increased after implementation then plateaued over time. McNiven et al. identified lack of time, system complexity, and lack of feedback as barriers to use of an existing web-based reporting system and then developed a telephone-based interactive voice response system to reduce reporting burden. Reporting rates increased and the time required to submit reports declined.^61^

Key strengths of this study included a cluster-randomized design, the involvement of senior hospital leaders who co-developed the intervention, a proactive and clinician-centered process for prioritizing safety issues, and a novel focus on the quality of information within reports. Safety is an emergent property that results from numerous small actions clinicians take each day, making engagement essential, and nurses on SAFE Loop units were eager to participate in choosing the Target Events. Additionally, the SAFE Loop provided nurses with a miniature course in human factors engineering that trained them to recognize hidden system failures that may contribute to safety events. Incident reporting has been successful in other high-risk industries because it is employed to elicit detailed qualitative stories about these preconditions for error.^18–21^ To produce improvements in the richness of information in hospital incident reports, nurses need more extensive training, reinforcement over time, and personalized feedback.^62^

Subsequent analyses within the present trial will consider nurses’ attitudes toward reporting and patient safety, rates of medication errors and adverse events among hospitalized patients, and implementation of the intervention. Limitations of this trial include completing only one SAFE Loop cycle on each unit, so sustainability is uncertain; however, some unit leaders asked us to address a second medication problem after the trial ended. Due to the multifaceted nature of the SAFE Loop, our present findings cannot distinguish the effectiveness of individual components, such as the online training module, from simply greater attention to reporting. After 2020, the use of float pool nurses rose at the study site, increasing the risk of contamination; however, reporting rates did not rise in the usual care arm. We studied medication-related incidents, so the effectiveness of the SAFE Loop is uncertain in other contexts, such as surgical incidents. Finally, because this was a single-site study, future work would be needed to assess generalizability to other hospitals and types of clinicians, like physicians, who rarely participate in incident reporting.^15,24^

## CONCLUSION

The SAFE Loop is a novel clinician-centered, proactive intervention that can improve hospital incident reporting systems by focusing on local safety concerns and increasing reporting rates.

## Data Availability

Study data include sensitive confidential information from the study site; therefore, data sharing is not feasible.

## Acknowledgements

We are grateful for the partnership and assistance of David Marshall, Rita Shane, Anita Gerard (senior administrators in nursing and pharmacy); Laura Daniels, Oscar Abarca, Pamela De La Cruz, Rowena Pratap, Kristoffer Alberto, Luba Tashlyk, Carol Mention, Saisunee Vongkavivathanakul, Jimmy Nguyen, Melanie Barone, Kimako Desvignes, Herson Portillo, Teresa Tandoc, Ann Gilligan, Alice Chan, Maureen Chin (nursing unit leaders); Rollin J. (Terry) Fairbanks, Patricia McGaffigan, Nancy Dunton, Robert Imhoff, and Matthew Grissinger (external advisors): Connie Ulrich (data and safety monitor); Karen Kaiser, Sara McCleskey, Joshua Pevnick, Xi Zhu (technical advice); nurses on study nursing units (4NW, 3NW, 5N, 5SCCT, 6N, 6S, 3SE/SW, 4SE/SW, 7E/7NW, 2SCCT, 4N-SCCT/6-SCCT, 4S-SCCT, 4NE); Annette Bell, Grace Rangel, Maxim Ptacek (support staff).

## MeSH Terms

Patient safety, Risk management (includes incident reporting), Ergonomics (includes human factors engineering), Medication errors, Hospitals, Nursing care

## Trial Registration

ClinicalTrials.gov Number NCT05381441

## Ethical Disclosure

The Cedars-Sinai Institutional Review Board (IRB) approved this research (STUDY00001025). The IRB considered the intervention to be quality improvement work, and the data collection activities to be human subjects’ research. Informed consent was not required for activities described in this paper.

## Public Involvement Statement

This research project received ongoing input and feedback from external experts in medication safety, incident reporting, patient safety in hospitals, nursing quality of care, nursing research ethics. This included representatives of the Institute for Safe Medication Practices (ISMP) and the Hospital Quality Institute (HQI), two Patient Safety Organizations designated by the Agency for Healthcare Research and Quality (AHRQ).

## References

1. Bates DW, Levine DM, Salmasian H, et al. The Safety of Inpatient Health Care. N Engl J Med. Jan 12 2023;388(2):142–153. doi:10.1056/NEJMsa2206117

2. de Vries EN, Ramrattan MA, Smorenburg SM, Gouma DJ, Boermeester MA. The incidence and nature of in-hospital adverse events: a systematic review. Qual Saf Health Care. Jun 2008;17(3):216–23. doi:10.1136/qshc.2007.023622

3. Panagioti M, Khan K, Keers RN, et al. Prevalence, severity, and nature of preventable patient harm across medical care settings: systematic review and meta-analysis. Bmj. Jul 17 2019;366:l4185. doi:10.1136/bmj.l4185

4. Eldridge N, Wang Y, Metersky M, et al. Trends in Adverse Event Rates in Hospitalized Patients, 2010-2019. Jama. Jul 12 2022;328(2):173–183. doi:10.1001/jama.2022.9600

5. Reason J. Human error: models and management. Bmj. Mar 18 2000;320(7237):768–70. doi:10.1136/bmj.320.7237.768

6. DiCuccio MH. The Relationship Between Patient Safety Culture and Patient Outcomes: A Systematic Review. J Patient Saf. Sep 2015;11(3):135–42. doi:10.1097/pts.0000000000000058

7. Wood LJ, Wiegmann DA. Beyond the corrective action hierarchy: A systems approach to organizational change. Int J Qual Health Care. Sep 23 2020;32(7):438–444. doi:10.1093/intqhc/mzaa068

8. Joint Commission. Patient Safety Systems (PS) Chapter,. Comprehensive Accreditation Manual for Hospitals. July 1, 2026. https://www.jointcommission.org/en-us/knowledge-library/support-center/standards-interpretation/patient-safety-systems-chapter

9. Shojania KG. Incident Reporting Systems: What Will It Take to Make Them Less Frustrating and Achieve Anything Useful? Jt Comm J Qual Patient Saf. Dec 2021;47(12):755–758. doi:10.1016/j.jcjq.2021.10.001

10. Vincent C. Clinical risk management: Enhancing patient safety. BMJ Publishing group; 2001.

11. Schiff G, Shojania KG. Looking back on the history of patient safety: an opportunity to reflect and ponder future challenges. BMJ Qual Saf. Feb 2022;31(2):148–152. doi:10.1136/bmjqs-2021-014163

12. Hibbert PD, Molloy CJ, Schultz TJ, Carson-Stevens A, Braithwaite J. Comparing rates of adverse events detected in incident reporting and the Global Trigger Tool: a systematic review. Int J Qual Health Care. Jul 25 2023;35(3)doi:10.1093/intqhc/mzad056

13. Gampetro PJ, Nickum A, Schultz CM. Perceptions of U.S. and U.K. Incident Reporting Systems: A Scoping Review. J Patient Saf. Aug 1 2024;20(5):360–369. doi:10.1097/pts.0000000000001231

14. Nuckols T. Incident Reporting: More Attention to the Safety Action Feedback Loop, Please. Perspectives on Safety blog. 1 Sep 2011, 2011. Accessed 30 Oct 2019. https://psnet.ahrq.gov/perspective/incident-reporting-more-attention-safety-action-feedback-loop-please

15. Nuckols TK, Bell DS, Liu H, Paddock SM, Hilborne LH. Rates and types of events reported to established incident reporting systems in two US hospitals. Qual Saf Health Care. Jun 2007;16(3):164–8. doi:10.1136/qshc.2006.019901

16. Goekcimen K, Schwendimann R, Pfeiffer Y, Mohr G, Jaeger C, Mueller S. Addressing Patient Safety Hazards Using Critical Incident Reporting in Hospitals: A Systematic Review. J Patient Saf. Jan 1 2023;19(1):e1–e8. doi:10.1097/pts.0000000000001072

17. Kepner S JR. Patient Safety Trends in 2023: An Analysis of 287,997 Serious Events and Incidents From the Nation’s Largest Event Reporting Database. Patient Safety. 2024;6(1)doi:10.33940/001c.116529

18. Nuckols TK, Bell DS, Paddock SM, Hilborne LH. Contributing factors identified by hospital incident report narratives. BMJ Quality & Safety. 2008;17(5):368–372.

19. Cohen TN, Berdahl CT, Coleman BL, et al. Medication Safety Event Reporting: Factors That Contribute to Safety Events During Times of Organizational Stress. J Nurs Care Qual. 2024 Jan-Mar 01 2024;39(1):51–57. doi:10.1097/NCQ.0000000000000720

20. Cohen TN, Wiegmann DA, Reeves ST, Boquet AJ, Shappell SA. Coding Human Factors Observations in Surgery. Am J Med Qual. Sep/Oct 2017;32(5):556–562. doi:10.1177/1062860616675230

21. Scott J, Dawson P, Heavey E, et al. Content Analysis of Patient Safety Incident Reports for Older Adult Patient Transfers, Handovers, and Discharges: Do They Serve Organizations, Staff, or Patients? J Patient Saf. Dec 1 2021;17(8):e1744–e1758. doi:10.1097/pts.0000000000000654

22. Atwal A, Phillip M, Moorley C. Senior nurses’ perceptions of junior nurses’ incident reporting: A qualitative study. J Nurs Manag. Sep 2020;28(6):1215–1222. doi:10.1111/jonm.13063

23. Feeser VR, Jackson AK, Savage NM, et al. When Safety Event Reporting Is Seen as Punitive: “I’ve Been PSN-ed!”. Ann Emerg Med. Apr 2021;77(4):449–458. doi:10.1016/j.annemergmed.2020.06.048

24. Anderson MJ, Stephens WA, Levy BE, Newcomb MR, Harris AM. Barriers to Incident Reporting by Physicians: A Survey of Surgical Residents and Attending Physicians. Cureus. Jun 2024;16(6):e62850. doi:10.7759/cureus.62850

25. Woods D. Improving the reporting and analysis of incidents. Enhancing Patient Safety and Reducing Errors in Health Care, Chicago. 1999;

26. Agency for Healthcare Research and Quality. Reporting Patient Safety Events. Updated January 2019. Accessed 04/04, 2019. https://psnet.ahrq.gov/primers/primer/13/reporting-patient-safety-events

27. Rogers E. Diffusion of Innovations, 5th Edition. Free Press; 2003:543.

28. Greenhalgh T, Robert G, Macfarlane F, Bate P, Kyriakidou O. Diffusion of innovations in service organizations: systematic review and recommendations. Milbank Q. 2004;82(4):581–629. doi:10.1111/j.0887-378X.2004.00325.x

29. Batalden PB, Davidoff F. What is “quality improvement” and how can it transform healthcare? Qual Saf Health Care. Feb 2007;16(1):2–3. doi:10.1136/qshc.2006.022046

30. Leis JA, Shojania KG. A primer on PDSA: executing plan-do-study-act cycles in practice, not just in name. BMJ Qual Saf. Jul 2017;26(7):572–577. doi:10.1136/bmjqs-2016-006245

31. Diller T, Helmrich G, Dunning S, Cox S, Buchanan A, Shappell S. The human factors analysis classification system (HFACS) applied to health care. American Journal of Medical Quality. 2014;29(3):181–190.

32. Damschroder LJ, Aron DC, Keith RE, Kirsh SR, Alexander JA, Lowery JC. Fostering implementation of health services research findings into practice: a consolidated framework for advancing implementation science. Implement Sci. Aug 7 2009;4:50. doi:10.1186/1748-5908-4-50

33. Powell BJ, Waltz TJ, Chinman MJ, et al. A refined compilation of implementation strategies: results from the Expert Recommendations for Implementing Change (ERIC) project. Implement Sci. Feb 12 2015;10:21. doi:10.1186/s13012-015-0209-1

34. Agency for Healthcare Research and Quality. Medication Errors and Adverse Drug Events. Agency for Healthcare Research and Quality,. Updated 1/2019. Accessed 5/18, 2019. https://psnet.ahrq.gov/primers/primer/23/Medication-Errors-and-Adverse-Drug-Events

35. Cloete L. Reducing medication errors in nursing practice. Cancer Nursing Practice. 2015;14(1)

36. Hopewell S, Chan AW, Collins GS, et al. CONSORT 2025 statement: updated guideline for reporting randomised trials. Bmj. Apr 14 2025;389:e081123. doi:10.1136/bmj-2024-081123

37. Zwarenstein M, Treweek S, Gagnier JJ, et al. Improving the reporting of pragmatic trials: an extension of the CONSORT statement. Bmj. Nov 11 2008;337:a2390. doi:10.1136/bmj.a2390

38. Campbell MK, Piaggio G, Elbourne DR, Altman DG. Consort 2010 statement: extension to cluster randomised trials. Bmj. Sep 4 2012;345:e5661. doi:10.1136/bmj.e5661

39. Ogrinc G, Davies L, Goodman D, Batalden P, Davidoff F, Stevens D. SQUIRE 2.0 (Standards for QUality Improvement Reporting Excellence): revised publication guidelines from a detailed consensus process. BMJ Qual Saf. Dec 2016;25(12):986–992. doi:10.1136/bmjqs-2015-004411

40. Nuckols TK. Clinical Trial Protocol: A Cluster Randomized Controlled Trial Comparing the Safety Action Feedback and Engagement (SAFE) Loop With an Established Incident Reporting System, ClinicalTrials.gov ID NCT05381441. 2022. Accessed 2022/02/17/. https://clinicaltrials.gov/study/NCT05381441

41. Berdahl CT, Henreid AJ, Cohen TN, et al. Comparing the Safety Action Feedback and Engagement (SAFE) Loop with an established incident reporting system: Study protocol for a pragmatic cluster randomized controlled trial. Contemp Clin Trials Commun. Oct 2023;35:101192. doi:10.1016/j.conctc.2023.101192

42. Seferian E, Berdahl CT, Coleman B, et al. The Safety Action Feedback and Engagement (SAFE) Loop: Initial Testing and Refinement of a Novel Intervention to Enhance Hospital Incident Reporting and Patient Safety. J Patient Saf. May 1 2026;22(3):215–224. doi:10.1097/pts.0000000000001451

43. Cohen TN, Nuckols TK, Berdahl CT, et al. Training Hospital Nurses to Write Detailed Narratives and Describe Contributing Factors in Incident Reports: The SAFER Education Program. Jt Comm J Qual Patient Saf. Apr 2025;51(4):305–311. doi:10.1016/j.jcjq.2025.01.002

44. Teryl K. Nuckols et al. The Safety Action Feedback and Engagement (SAFE) Loop Proactively Investigates Medication Safety Issues on Hospital Nursing Units: Intervention Arm of a Randomized Controlled Trial. Under review,. 2026

45. Harris PA, Taylor R, Thielke R, Payne J, Gonzalez N, Conde JG. Research electronic data capture (REDCap)—A metadata-driven methodology and workflow process for providing translational research informatics support. Journal of Biomedical Informatics. 2009/04/01/2009;42(2):377–381. 10.1016/j.jbi.2008.08.010

46. Harris PA, Taylor R, Minor BL, et al. The REDCap consortium: Building an international community of software platform partners. J Biomed Inform. Jul 2019;95:103208. doi:10.1016/j.jbi.2019.103208

47. Carayon P, Hundt AS, Karsh BT, et al. Work system design for patient safety: the SEIPS model. BMJ Quality & Safety. 2006;15(suppl 1):i50–i58.

48. Shappell SA WD. A Human Error Approach to Aviation Accident Analysis: The Human Factors Analysis and Classification System. Ashgate Press; 2003. Accessed 1/24/2019. https://dvikan.no/ntnu-studentserver/reports/A%20Human%20Error%20Approach%20to%20Aviation%20Accident%20Analysis.pdf

49. Charles R, Hood B, Derosier JM, et al. How to perform a root cause analysis for workup and future prevention of medical errors: a review. Patient Saf Surg. 2016;10:20. doi:10.1186/s13037-016-0107-8

50. Learn from Defects Tool. Agency for Healthcare Research and Quality, Rockville, MD. https://www.ahrq.gov/hai/cusp/toolkit/learn-defects.html

51. Hartwig SC, Denger SD, Schneider PJ. Severity-indexed, incident report-based medication error-reporting program. Am J Hosp Pharm. Dec 1991;48(12):2611–6.

52. Cohen TN, Francis SE, Wiegmann DA, Shappell SA, Gewertz BL. Using HFACS-Healthcare to Identify Systemic Vulnerabilities During Surgery. American Journal of Medical Quality. 2018:1062860618764316.

53. Shappell S, Wiegmann D. The Human Factors Analysis and Classification System-HFACS. 2000.

54. van Buuren S, Fredriks M. Worm plot: a simple diagnostic device for modelling growth reference curves. Stat Med. Apr 30 2001;20(8):1259–77. doi:10.1002/sim.746

55. Holm S. A Simple Sequentially Rejective Multiple Test Procedure. Scandinavian Journal of Statistics. 1979;6(2):65–70.

56. Bland JM, Altman DG. Multiple significance tests: the Bonferroni method. Bmj. Jan 21 1995;310(6973):170. doi:10.1136/bmj.310.6973.170

57. Rigby RA, Stasinopoulos DM. Generalized additive models for location, scale and shape. Journal of the Royal Statistical Society: Series C (Applied Statistics). 2005;54(3):507–554. 10.1111/j.1467-9876.2005.00510.x

58. R: A language and environment for statistical computing. R Foundation for Statistical Computing; 2025.

59. Swanson SL, Cavanaugh S, Patino F, et al. Improving Incident Reporting in a Hospital-Based Radiation Oncology Department: The Impact of a Customized Crew Resource Training and Event Reporting Intervention. Cureus. Apr 5 2021;13(4):e14298. doi:10.7759/cureus.14298

60. Kurapati S, Boyd CJ, King TW, Awad SS. Studying Institutional Situational Awareness Through Anonymous Incident Reporting. Qual Manag Health Care. Jul/Sep 2020;29(3):164–168. doi:10.1097/qmh.0000000000000257

61. McNiven B, Wu T, Brown AD. Novel Telephone-Based Interactive Voice Response System for Incident Reporting. Jt Comm J Qual Patient Saf. Dec 2021;47(12):809–813. doi:10.1016/j.jcjq.2021.09.010

62. Trumble E, Lodge J, Mandrusiak A, Forbes R. Systematic review of distributed practice and retrieval practice in health professions education. Adv Health Sci Educ Theory Pract. May 2024;29(2):689–714. doi:10.1007/s10459-023-10274-3

