## Appendix for "Effects of the SAFE Loop on Incident Reporting in Hospital Nursing Units: A Cluster Randomized Clinical Trial"

*Target Event definitions:* The ten events included:

1. <u>Limited Local Supply:</u> Potential delays in medication administration due to limited supply in the automated dispensing machines on the unit;
2. <u>Coordination with Dialysis:</u> Medication administration issues related to coordination of care with hemodialysis;
3. <u>Misplaced Home Meds:</u> Issues where patients’ home medications were not found or may have been left behind at discharge;
4. <u>Pain Med Dispensing:</u> Challenges pulling the correct pain medication from the automated dispensing machine under the correct prescribing order;
5. <u>Time Sensitive Meds:</u> Issues with the administration of time-sensitive medications around due times;
6. <u>Pseudonyms:</u> Risks of wrong-patient medication errors or unsafe conditions due to patient name pseudonyms;
7. <u>Operating Room (OR) to Intensive Care Unit (ICU) Handoffs:</u> Potentially unsafe medication conditions occurring during transitions of care from the OR to the ICU;
8. <u>Barcodes on Fluids:</u> Challenges scanning barcodes on large bags of fluid;
9. <u>Pain Med Orders:</u> Orders for pain meds that may be unclear on timing or selection among multiple drug and dosing options; and
10. <u>Antibiotic Delays:</u> Risks of delays in the administration of antibiotics to infants and children who may have serious bacterial infections.

### Appendix Figure A1: Effect of SAFE Loop Intervention on Rates of Eligible Incident Reports per 1,000 Patient-days on Each Nursing Unit, Adjusted Analyses

**(A) Rate of medication-related incident reports**

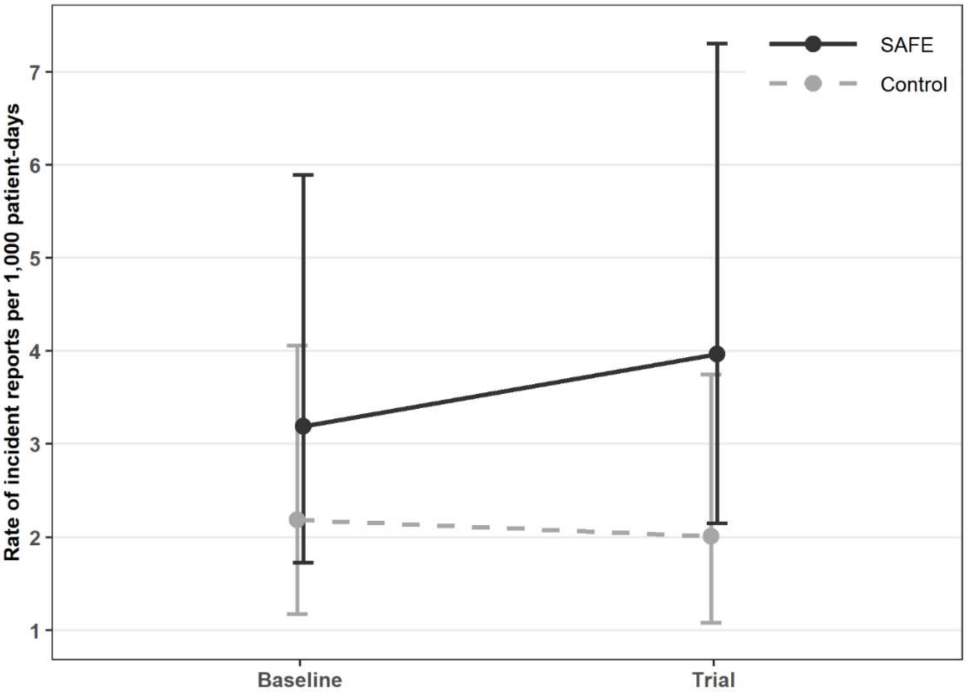


**(B) Rate of incident reports on Target Events**

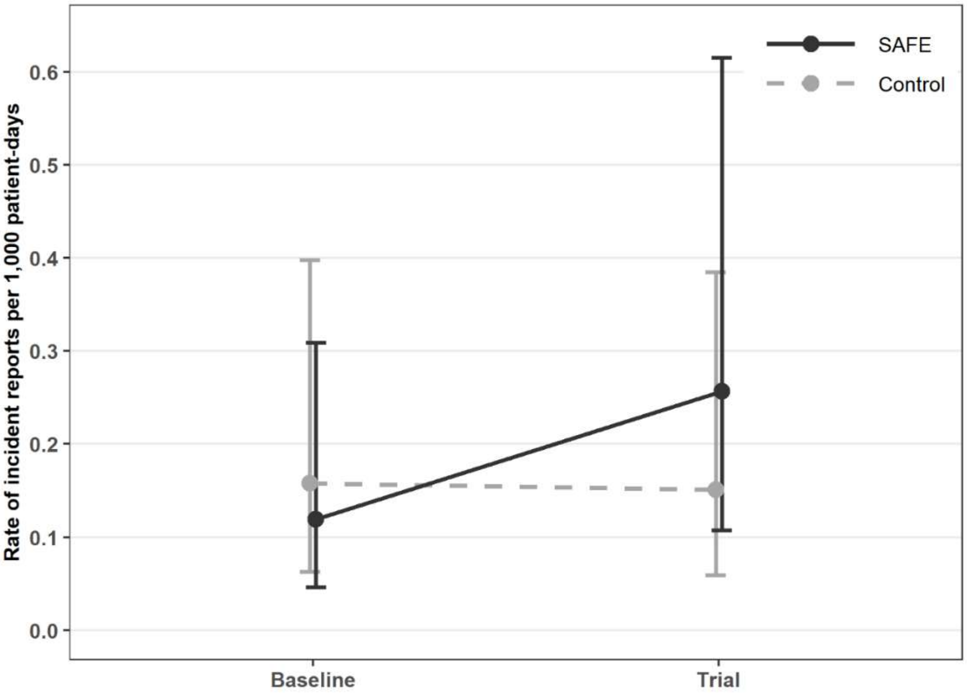


**Note**: Error bars represent the 95% confidence interval (CI) on the point estimate for the mean rate of incident reports at each period for each study arm.

### Appendix Table A1: Effect of SAFE Loop Intervention on Numbers of Contributing Work-System and Patient Factors per Incident Report on Target Events, Adjusted Analyses

| **Work-system factors per report** | **Baseline** | **Trial** | **Difference *** | **p-value** |
| --- | --- | --- | --- | --- |
| Nursing units in usual care arm, mean factors per report (95% CI) | 1.21<br>(0.95, 2.08) | 1.34<br>(0.93, 2.23) | 0.13<br>(-1.37, 1.55) † | > 0.99 † |
| Nursing units in SAFE Loop arm, mean factors per report (95% CI) | 1.38<br>(0.95, 2.45) | 1.21<br>(0.90, 1.75) | -0.17<br>(-2.06, 0.79) † | > 0.99 † |
| Difference in temporal change between arms (95% CI) | - | - | -0.30<br>(-3.31, 2.89) | 0.638 |
| **Patient factors per report** | **Baseline** | **Trial** | **Odds Ratio ‡** | **p-value** |
| Nursing units in usual care arm, mean probability that factor is present (95% CI) | 0.13<br>(0.02, 0.50) | 0.56<br>(0.22, 0.85) | 8.27<br>(0.43, 18.59) † | 0.276 † |
| Nursing units in SAFE Loop arm, mean probability that factor is present (95% CI) | 0.15<br>(0.03, 0.55) | 0.14<br>(0.03, 0.42) | 0.90<br>(0.11, 7.68) † | > 0.99 † |
| Difference in temporal change between arms (95% CI) | - | - | 0.11<br>(0.34, 4.95) | 0.117 |

Abbreviations: 95% CI, 95% confidence interval.

* Estimate (95% CI) is expressed as the difference in the marginal estimates of the outcome, averaged over all other variables included in the model.

† To account for multiple comparisons, confidence intervals were adjusted using the Bonferroni method and p-values were adjusted using the Holm method.

‡ Estimate (95% CI) is an odds ratio, averaged over all other variables included in the model.
